# Neuromelanin-sensitive MRI reveals BMI-related differences in midbrain dopamine metabolism, iron and inhibitory control

**DOI:** 10.64898/2026.12.09.26370072

**Authors:** A Papantoni, K Wengler, VL Darcey, JH Liu, ER Seago, AG DiFeliceantonio, KS Burger

## Abstract

In preclinical models, obesity is known to impact dopamine signaling and cognitive functioning, however findings in humans are inconsistent due to brain imaging limitations and the complexity of dopaminergic neurotransmission. Here, we utilized neuromelanin-sensitive magnetic resonance imaging (NM-MRI), a validated proxy for midbrain dopamine metabolism, to test the relationships among presynaptic dopamine, adiposity, and inhibitory control. We also assessed an iron-sensitive single-echo EPI-derived eR2* measure. Fifty-eight adults (age=24.6±5.6y; BMI=25.6±4.1kg/m^2^; 57% female) completed the scans and tasks assessing response inhibition and cognitive flexibility. NM-MRI signal in the midbrain showed a negative quadratic relationship with BMI, where individuals at lower BMI had greater NM-MRI signal, but at higher BMI, NM-MRI signal decreased, with effects more pronounced in the substantia nigra pars compacta. BMI moderated the relationship between NM-MRI signal and both response inhibition (commission errors) and eR2*, demonstrating positive correlations at lower BMIs, with greater NM-MRI signal linked to better response inhibition and greater midbrain eR2* signal. These correlations were not evident at higher BMIs. Thus, the coupling among midbrain dopamine metabolism, brain iron, and inhibitory control seen at lower BMI was no longer evident at elevated body mass. This provides insight to a potential mechanism for the established association between obesity and compromised cognition and reward functions. Here, we present a highly novel in vivo characterization of presynaptic midbrain dopamine metabolism across the adult BMI spectrum; they also highlight the need for multi-modal neuroimaging studies to facilitate interpretation of neurochemical changes across metabolic conditions.

**Highlights:**

- A presynaptic proxy measure of midbrain dopamine metabolism is associated with BMI
- A quadratic model of BMI and midbrain dopamine was a better fit than a linear model
- Higher BMI disrupts the relationship between midbrain dopamine and midbrain iron
- Higher BMI disrupts the relationship between midbrain dopamine and response inhibition

## 1 Introduction

Dopaminergic pathways regulate eating behavior and obesity (1). Animal studies show that diet-induced obesity downregulates striatal D2 receptors (2) and suppresses dopamine release (3), suggesting chronic exposure to an obesogenic diet produces a reward-deficient state driving compensatory overconsumption (4). In humans, evidence for obesity-related dopamine alterations remains inconsistent (1,5). Positron emission tomography (PET) studies commonly report inverse associations between body mass index (BMI) and striatal D2 receptor availability (6,7) – a pattern paralleled in substance abuse (8,9). While null findings also exist (10,11), most recent PET studies suggest that adiposity is associated with elevated background striatal dopamine levels (dopamine tone) (12).

The relationship between presynaptic dopamine synthesis and postsynaptic receptor availability in humans remains unclear (13), as does whether obesity modifies it. PET findings vary widely due to radiotracer choice, obesity severity, and metabolic states (5), with a review proposing a non-linear relationship between dopamine tone and adiposity (14). A recent magnetic resonance imaging (MRI) meta-analysis further found that midbrain grey matter density and food-cue responsivity are both reduced in obesity (15). These inconsistencies highlight the need for new methods to fully map dopaminergic signaling in obesity, clearly differentiating between presynaptic midbrain dopamine metabolism, dopamine tone, phasic dopamine release and postsynaptic dopaminergic signaling. While most work has focused on the latter components, the relationship between obesity and midbrain dopamine metabolism – the primary source of the central dopamine signal – remains largely unexamined.

To address this gap, we employed two complementary noninvasive proxy measures of midbrain dopamine metabolism. First, neuromelanin-sensitive MRI (NM-MRI) has emerged as a proxy of presynaptic dopamine metabolism (16), using magnetization transfer to generate a contrast-to-noise ratio between areas with high neuromelanin content and surrounding white matter (16). Neuromelanin (NM) is a dark insoluble pigment synthesized via non-enzymatic iron-dependent oxidation of dopamine, forming NM-containing organelles that accumulate in midbrain dopamine neurons (17,18), reflecting cumulative dopamine biosynthesis until cell death. NM-MRI signal correlates with postmortem NM concentrations and with PET and functional MRI (fMRI) measures of striatal dopamine release and midbrain blood flow (16). NM-MRI has been applied in Parkinson’s disease, where neuronal degeneration markedly reduces signal (17), and extended to schizophrenia (19), obsessive-compulsive disorder (20), and substance-use disorder (21).

Second, brain iron accumulation represents another complementary midbrain dopamine marker, as nonheme iron is a necessary cofactor for dopamine synthesis (22). Atypical iron concentration in the basal ganglia and midbrain is linked to neurological disorders and cognitive impairment (23,24), while obesity and insulin resistance correlate with increased caudate iron load (25). Under physiologic conditions, midbrain iron is sequestered within NM–iron complexes (23). When this buffering system becomes saturated, excess free iron promotes oxidative stress and neuronal injury (23), as seen in Parkinson’s disease (26). Iron’s paramagnetic properties enable iron quantification via T2*-weighted echo-planar imaging (27,28).

Based on PET evidence linking adiposity to dopamine tone in the striatum (12), we explored whether this relationship extends to midbrain dopamine via NM-MRI signal. Given the coupling of iron and NM in the midbrain, we hypothesized that NM-MRI signal and iron would be positively associated, with higher BMI leading to dysregulation of that balance. We further tested whether NM-MRI signal is associated with response inhibition and cognitive flexibility and whether BMI moderated these associations, as we predicted for the dopamine-iron balance.

## 2 Methods

### 2.1 Sample and Experimental Design

Sixty-nine (n=69) participants were recruited from the Chapel Hill area in North Carolina between 2022 and 2023 to complete a study investigating neurobehavioral factors that influence eating behavior. Inclusion criteria were: 1) age 18-45 years, 2) BMI between 18.5-40 kg/m^2^. Exclusion criteria were: 1) contraindications of MRI (e.g. metal implants, pregnancy, pacemakers), 2) self-reported current or past diagnoses of an eating disorder, 3) medication use that could affect appetite and weight (e.g., metformin, levothyroxine, ADHD stimulant medication), 4) allergy or intolerance to study foods, 5) diagnosis of a major psychiatric disorder (e.g., schizophrenia, bipolar disorder, ADHD). Individuals who reported a diagnosis of depression or anxiety and reported taking an antidepressant or anti-anxiety medication without a dosage change within the last 3 months were considered eligible. The Institutional Review Board of the University of North Carolina at Chapel Hill approved all methods and study participants gave written consent. Out of the 69 participants providing informed consent, 2 were excluded because they were ineligible, 1 could not complete the MRI scan due to unforeseen contraindications, 6 were lost to follow up. Sixty (n=60) participants completed the MRI scan and cognitive tasks described below. Of these 60 participants, 1 failed the visual inspection for the NM-MRI image quality and 1 was a statistical outlier for the NM-MRI contrast-to-noise ratio (CNR) value, resulting in a final analytic sample of 58 participants (33 females and 25 males). Certain analyses had smaller sample sizes based on task compliance and/or statistical outliers (i.e., values excluded if < Q1-1.5*IQR OR > Q3+1.5*IQR). Sample sizes are explicitly stated in the results section and a flow diagram of participant recruitment, enrollment and analyses is provided in **Figure 1**. Of the 58 participants, 6 (10.3%) reported taking an antidepressant/anti-anxiety medication and medication that might interact with dopaminergic pathways [sertraline (n=3), venlafaxine (n=1), bupropion and escitalopram (n=1), armodafinil (n=1)]. All six reported no dosage change in the last 3 months. When adjusting for this medication usage, results remained largely unchanged as shown in **Supplementary Material**. All measures described here were completed during a single study visit after a 4-hour fast. Upon arrival, participants had their height and weight measured to calculate BMI and they answered basic demographic questions.

**Figure 1.**
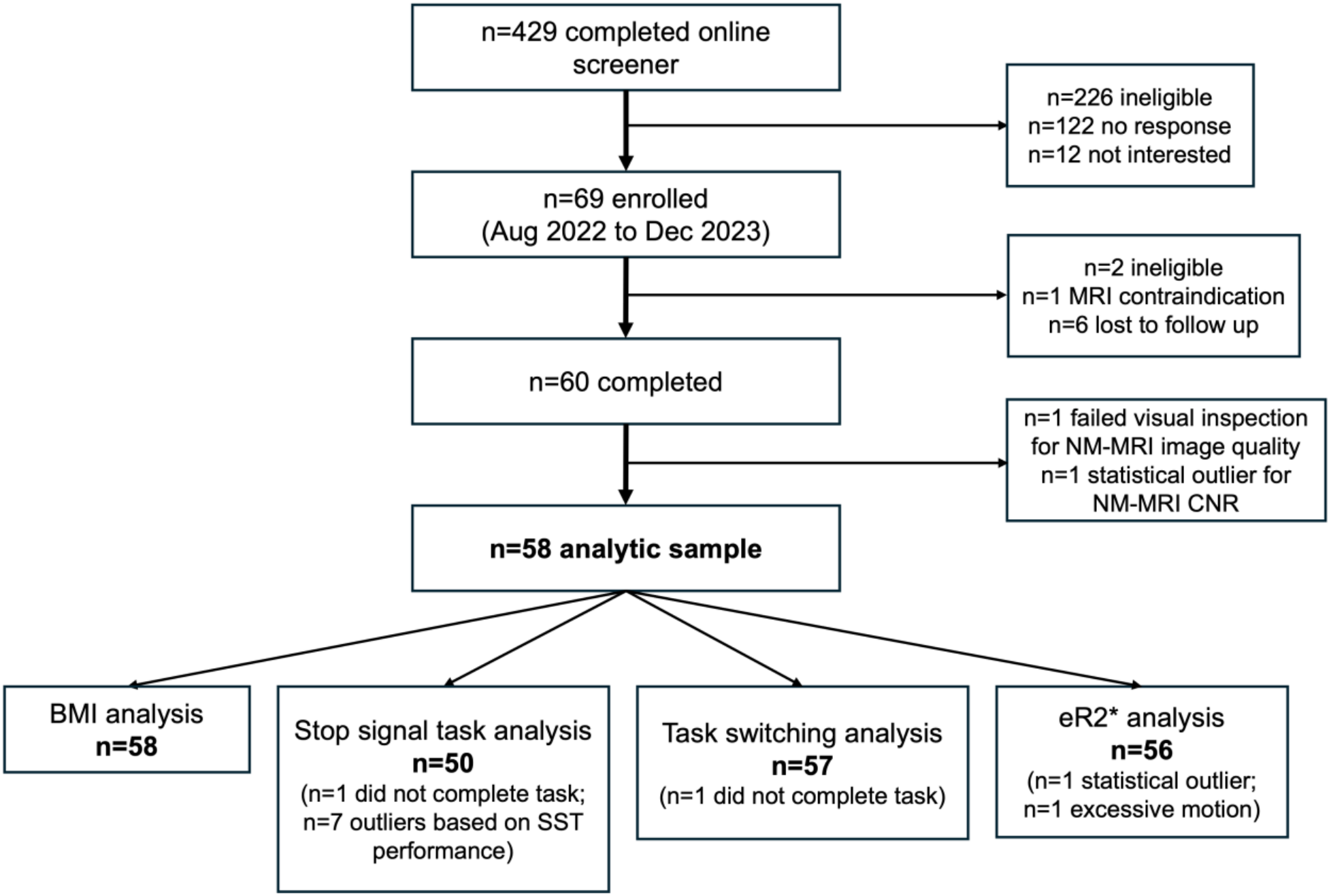
Participant flowchart.

### 2.2 Cognitive Measures

#### 2.2.1 Cognitive flexibility

A task switching paradigm was used to measure cognitive flexibility. Task-switching paradigms have long been used as a reliable measure of executive function and cognitive flexibility (29,30). The task was run in PsychoPy (v2022.1.1). In each trial, participants were shown a number-letter pair on the screen and were asked to respond only either to the number or the letter on the screen. Trials directly following a change in the task to be performed (switching from letter to number or number to letter) are called switch trials and are considered more difficult and less accurate than nonswitch trials. The main outcome variable assessed was latency score, calculated as [average RT for switch trials] minus [average RT for nonswitch trials]. Higher scores indicate greater costs to switching as it takes someone longer to respond to the switch vs. nonswitch trials, with lower scores representing greater cognitive flexibility.

#### 2.2.2 Response inhibition

The stop signal task (SST) was used to measure response inhibition (31). The SST was adapted from Pickering et al. 2020 (32) and run in PsychoPy (v2022.1.1). Participants were instructed to press the letter ‘O’ or ‘P’ on the keyboard, depending on the direction of the arrow (leftward or rightward, respectively) as quickly as they could. For the Stop trials, a red square appeared for 70ms after a variable stop-signal delay (SSD) following the Go stimulus, and participants were instructed to withhold their response. The main outcome variable of the task, stop-signal reaction time (SSRT), provides an individualized measure of inhibitory control by estimating the time it takes to stop an already initiated response. Lower SSRT indicates better response inhibition (33,34). The SSRT was estimated using the quantile method (33,35) and reflects the average time that an individual requires to successfully inhibit a motor response approximately 50% of the time (33,35–37), with longer SSRTs representing poorer response inhibition. We used the criteria described in (36) to exclude outliers and participants who did not follow task instructions. In total, seven participants were outliers due to poor task performance and were removed from all outcome variable calculations. In addition to the SSRT, we used the commission error rate as a second outcome variable. Commission error rate represents the percent of Stop trials where participants failed to inhibit their response (i.e., impulsively pressed the button).

Further details on the tasks, including detailed timing and quality control measures, can be found in the **Supplementary Material**. Prior to these cognitive tasks, participants reported their hunger using a visual analog scale (VAS) anchored by -100 to 100.

### 2.3 Imaging Data and Analysis

Anatomical and functional imaging data were collected in a Siemens Prisma 3T scanner (Siemens Medical Solutions, Munich, Germany) using a 32-channel head coil at UNC’s Biomedical Research Imaging Center. Two different Siemens Prisma 3T scanners were used to acquire MRI data – acquisition parameters remained nearly identical between scanners. Detailed acquisition parameters for all structural and functional data can be found in the **Supplementary Material**.

To account for between-scanner variation, we used a popular MRI data harmonization technique, ComBat (38–40), which successfully removes inter-site technical variability while preserving inter-site biological variability. ComBat uses an empirical Bayes framework to improve the estimation of the scanner-specific parameters for small sample sizes and allows for control of biological covariates. ComBat has been previously applied to both multi-site fMRI (41) and NM-MRI data (42). Following prior recommendations (39), ComBat harmonization was applied after image preprocessing but prior to statistical analyses.

#### 2.3.1 NM-MRI

##### Preprocessing

Prior to preprocessing, all raw NM-MRI images were visually inspected for artifacts and motion. One subject failed the quality control check and was excluded from analysis (as indicated in section 2.1 above). The 5 NM-MRI acquisitions collected per participant – each 1m48s for a total of 9m02s – were concatenated and denoised using the MRtrix3 software package (43). To preprocess the NM-MRI data we followed previously established protocols (44). Data were preprocessed in MATLAB (MathWorks, Natick, MA) using SPM12 (Wellcome Department of Imaging Neuroscience, London, UK). First, the acquisitions were realigned to the first acquisition to correct for inter-acquisition motion using Advanced Normalization Tools (ANTs) Registration (45) to perform 6-parameter rigid-body registration. The motion corrected NM-MRI images were subsequently averaged in SPM12. The average NM-MRI image was coregistered to the T1w image using 6-parameter rigid-body registration in ANTs. The T1w image was spatially normalized to a standard MNI template and the same warping parameters were applied to the average coregistered NM-MRI image. The resulting spatially normalized NM-MRI images had a resolution of 1mm isotropic. The spatially normalized NM-MRI images were smoothed using Gaussian smoothing kernel with a full width at half maximum (FWHM) of 1 mm in Analysis of Functional NeuroImages (AFNI) software (46).

##### Analysis

The regions of interest (ROIs) used for the NM-MRI voxelwise regression analysis were a mask of the SN-VTA and a mask of the crus cerebri (CC), a white matter region known to have minimal neuromelanin content (16) which was used as a reference region. The SN-VTA complex mask used here was based on the mask from a previous study (16), where the SN-VTA region was manually traced on a template NM-MRI image (an average of normalized NM-MRI scans from 40 individuals) in conjunction with the SNc, SN pars reticulata (SNr), VTA and parabrachial pigmented nucleus (PBP) masks as defined from high-resolution probabilistic atlases (47–49), resulting in an SN-VTA mask of 1183 voxels. The CC mask used here was a slightly smaller version of a manually traced CC mask from another study sample (16) to remove voxels that were either too close to the SN-VTA complex mask or too close to the edges of the midbrain, resulting in a CC mask of 697 voxels. **Supplementary Figure 1*A*** shows the masks overlaid on the average NM image from our study sample. Specific subnuclei within the SN-VTA complex were defined from high-resolution probabilistic atlases in MNI space (47–49), thresholded at 60% resulting in three additional ROI masks: SNc (301 voxels), SNr (536 voxels), VTA-PBP (297 voxels). 49 voxels in the SN-VTA mask had a very low probability of inclusion in these three ROIs, so they were not assigned in any of these regions. **Supplementary Figure 1*B*** shows these masks overlaid on the average NM image from our study sample.

Data were preprocessed in MATLAB (MathWorks, Natick, MA) using custom code. Following established protocols (16,44), for each participant, the NM-MRI CNR at each voxel in the NM-MRI image was calculated as the percent signal difference in NM-MRI signal intensity at a given voxel (*I_V_*) from the mode signal intensity in the crus cerebri (*I_CC_*), as *CNR_V_* = {[*I_V_* – mode (*I_CC_*)]/mode(*I_CC_*)}*100. Mode(*I_CC_*) was calculated for each participant from a kernel-smoothing-function fit of a histogram of all voxels in the CC mask. The resulting CNR values of each voxel within the SN-VTA mask were harmonized using ComBat. To preserve biological variability in the data, the ComBat harmonization model included a design matrix for the biological covariates of interest (age, BMI, sex, race/ethnicity). The harmonized NM-MRI CNR was used in robust voxelwise regression analyses with variables of interest as described in section 2.4 below.

#### 2.3.2 Functional MRI

##### Preprocessing

fMRI data were preprocessed using the fMRIPrep 20.2.7 pipeline (50). Prior to preprocessing, DICOMS were converted to the Brain Imaging Data Structure (BIDS) format (51) and the first 4 volumes of each functional run were trimmed. Anatomical data preprocessing included skull stripping using ANTs; brain tissue segmentation using FSL’s (FMRIB Software Library, www.fmrib.ox.ac.uk/fsl) Automated Segmentation Tool (FAST); volume-based spatial normalization to Montreal Neurological Institute (MNI) 152-Asymmetrical space through nonlinear registration using ANTs. Functional data were corrected for field map distortions and co-registered to the anatomical data using FSL’s FMRIB’s Linear Image Registration Tool (FLIRT) with boundary-based registration. Functional data were slice-time corrected using AFNI, with slices realigned in time to the middle of each TR. Functional data were additionally motion corrected using FSL’s MCFLIRT and resampled into MNI 152-Asymmetrical space.

##### Analysis

To calculate single-echo EPI-derived eR2*, we used the same SN-VTA mask from the NM-MRI analysis and the splenium of the corpus callosum as a within-subject white matter reference region. This white matter region was selected based on previously published studies (52,53). To determine whether any associations found between eR2* and NM-MRI CNR were specific to relative iron-sensitive SN-VTA signal, we also used the Intracalcarine cortex (ICC) as a gray matter control ROI. The three ROI masks (SN-VTA, ICC, splenium of corpus callosum) were resampled and warped to the functional MRI data space using FSL resulting in a voxel resolution of 3×3×3 mm^3^. ROIs can be seen in **Supplementary Figure 1*C***. T2* data were estimated from the single-shot EPI resting-state fMRI images acquired for each participant after all fMRI preprocessing steps had been completed. We followed the process described in (53), where each volume was first normalized to its own mean, and the normalized signal was then averaged, voxel-wise, across all functional volumes from all available runs of the fMRI acquisition. Then, for each subject, we computed the spatial mean T2*-weighted signal intensity across all voxels within each ROI (SN-VTA, ICC, splenium of corpus callosum). For each participant, functional volumes that had framewise displacement values greater than 0.5mm were excluded from the T2* calculations due to excessive motion. If a participant had more than 25% of the functional volumes within each run excluded due to excessive motion, the participant was excluded from further analysis (1 participant excluded). Normalized T2* values were inverted to get R2*, as higher iron deposition is inversely related to T2* (54). R2* values from the SN-VTA and the ICC were each divided by the R2* values from our reference region (splenium of corpus callosum) to get the estimated normalized single-echo EPI-derived R2*, denoted as eR2*. It should be noted that eR2* relies on field inhomogeneities due to iron content and is not likely influenced by acute functional changes induced by tasks (53) with the relationship between T2* and parenchymal iron having been validated via postmortem human studies (27,55). eR2* values were calculated from the normalized T2* values as shown below:

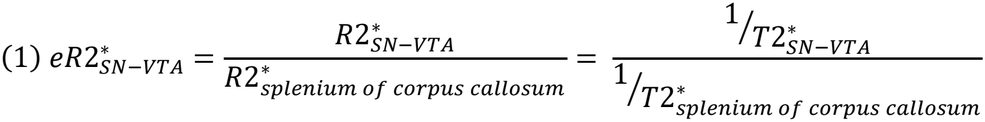

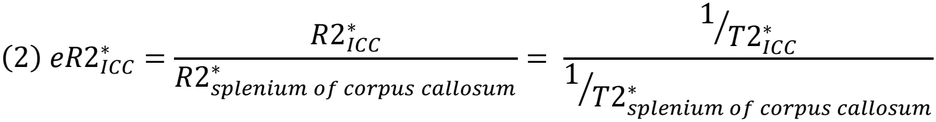

The resulting eR2* values were harmonized using ComBat. To preserve biological variability in the data, the ComBat harmonization model included a design matrix for the biological covariates of interest (age, BMI, sex, race/ethnicity). The harmonized eR2* values were used as described in section 2.4 below.

To verify eR2* signal did not substantially vary over the course of the fMRI paradigm, we looked at the test-retest reliability of the normalized T2* values between runs. All three ROIs showed good or excellent reliability (intraclass coefficients: 0.952 for SN-VTA, 0.861 for intracalcarine cortex, 0.870 for splenium of corpus callosum).

### 2.4 Group-Level Statistical Analysis

To explore the relationship between NM-MRI CNR, eR2*, BMI, and different aspects of cognitive function, we followed the framework established in previous NM-MRI CNR studies (16,21,44,56) using robust voxelwise linear regression analyses. Prior to further analysis, all CNR values that were greater than the 99^th^ percentile and lower than the 1^st^ percentile of the distribution of all CNR values in the sample were excluded (1.96% of all voxels across all participants excluded). Following that, we ran the following eight separate regression models:

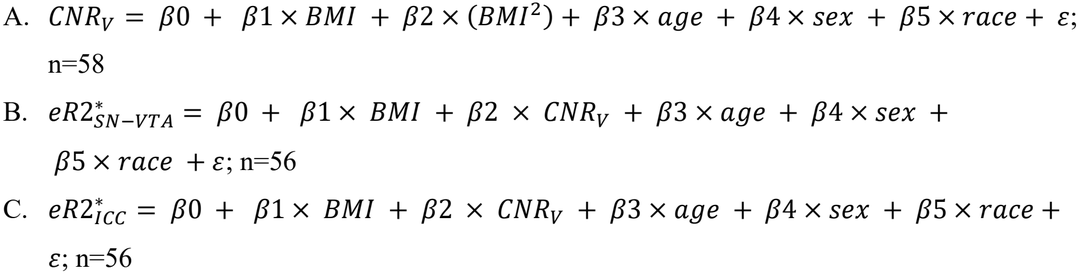

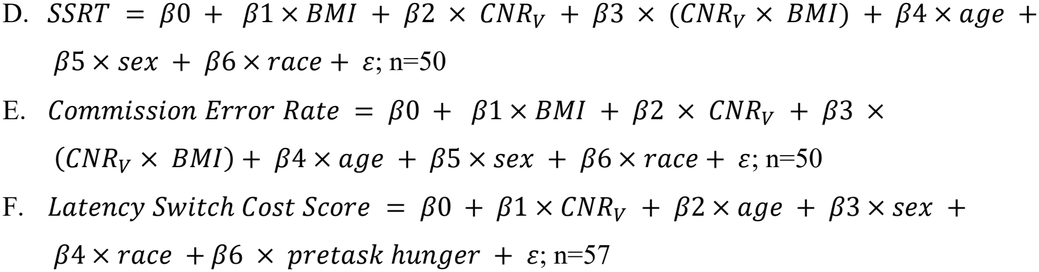

Post-hoc analyses:

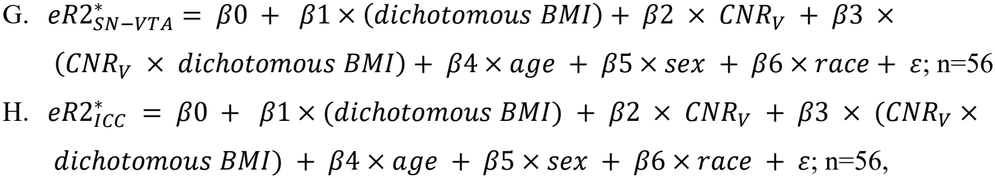

where CNR_V_ represents the CNR for every voxel V within the SN-VTA mask. For model A, we tested the quadratic relationship between dopamine and BMI as suggested by a comprehensive review of PET studies (14). In addition, race used in all models was dichotomized as White vs. non-White to reduce degrees of freedom and unreliable estimates as certain race categories within our sample had very few counts (see **Table 1**). For all models (A-H), the BMI value for one subject was deweighted and replaced with a value equivalent to 2 standard deviations above the mean, since the original BMI value was more than 3 standard deviations above the mean and was disproportionately influencing the significant results. For the eR2* models, the dichotomous BMI was defined as “less than 25” and “greater than or equal to 25.” Pre-task hunger was included only in model D because – although tested in all other models initially – it only improved model fit for model D. It was omitted from the other models for parsimony.

**Table 1.** Sample Characteristics (n=58)

|  | **FEMALE (N=33)** |  | **MALE (N=25)** |  | **TOTAL (N=58)** |  |
|---|---|---|---|---|---|---|
|  | ***Mean*** | ***SD*** | ***Mean*** | ***SD*** | ***Mean*** | ***SD*** |
| **AGE (YEARS)** | 25.1 | 5.7 | 24.0 | 5.6 | 24.6 | 5.6 |
| **BMI (KG/M<sup>2</sup>)** | 26.0 | 4.5 | 25.1 | 3.5 | 25.6 | 4.1 |
|  | ***N*** | ***%*** | ***N*** | ***%*** | ***N*** | ***%*** |
| **RACE/ETHNICITY** |  |  |  |  |  |  |
| Asian | 6 | 18.2 | 3 | 12.0 | 9 | 15.5 |
| Hispanic or Latino | 1 | 3.0 | 3 | 12.0 | 4 | 6.9 |
| Multiracial | 1 | 3.0 | 1 | 4.0 | 2 | 3.4 |
| Non-Hispanic Black | 3 | 9.1 | 2 | 8.0 | 5 | 8.6 |
| Non-Hispanic White | 21 | 63.6 | 16 | 64.0 | 37 | 63.8 |
| Other | 1 | 3.0 | 0 | 0 | 1 | 1.7 |
| **BMI CATEGORY** |  |  |  |  |  |  |
| Recommended range | 16 | 48.5 | 15 | 60.0 | 31 | 53.4 |
| Overweight | 9 | 27.3 | 8 | 32.0 | 17 | 29.3 |
| Obesity | 8 | 24.2 | 2 | 8.0 | 10 | 17.2 |
| **ANTIDEPRESSANT MEDICATION USAGE (YES)** | 4 | 12.1 | 2 | 8.0 | 6 | 10.3 |

Across all these regression models, the spatial extent of an effect (main or interaction) was defined as the number of voxels k (adjacent or nonadjacent) exhibiting a significant relationship between the variable of interest and CNR in the SN-VTA mask (voxel-level height threshold for t-test of regression coefficient, p < 0.05, one-sided). Because associations were estimated voxelwise (mass-univariate regression), the model yields a spatially varying coefficient field rather than a single coefficient; a mask-wide average of voxel coefficients is not interpretable and per-voxel confidence intervals cannot be pooled across spatially autocorrelated voxels. Hypothesis testing was based on a permutation test by computing the probability of observing k (the actual significant voxel count) relative to a null distribution of data voxel counts created by randomly shuffling the variable of interest across individuals 10,000 times. The permutation test did not shuffle the position of the voxels relative to each other, thus preserving the spatial autocorrelation across permutations. The count of significant voxels for positive and negative associations was tested and reported separately following previous reporting methodology (16,21,56,57). Results were considered significant at p_perm_<0.05.

For visualization of both significant and non-significant effects from the voxelwise regression model, we used the mean NM-MRI CNR for each subject across all available voxels in the entire SN-VTA mask (1183 voxels).

Lastly, to determine whether significant voxels from the voxelwise models were distributed disproportionately across subnuclei, we conducted chi-square tests of independence for significant vs. non-significant voxels across the subnuclei. Standardized residuals were used to identify which subnuclei were over- (residual >+2) or under-represented (residual <−2) among significant voxels.

## 3 Results

### 3.1 Sample Characteristics

The analytic sample consisted of n=58 adults (33 females; 25 males; **Table 1**). No significant differences were observed between sexes. Age (mean 24.6±5.6; range 18-41) was not significantly correlated with the mean NM-MRI CNR (r=0.182, p=0.172), but was positively correlated with the eR2* signal in the SN-VTA (r=0.593, p<0.001).

### 3.2 NM-MRI signal and BMI: inverted-U association

Voxelwise regression analysis testing for the relationship between BMI and NM-MRI CNR revealed a negative quadratic relationship (252 negative voxels, p_perm_=0.028; **Figure 2*A*, 2*B***), such that at low to moderate BMI levels, NM-MRI CNR was positively related to BMI; however, at higher BMI levels, NM-MRI CNR exhibited an inverse relationship with BMI. The statistically significant voxels were disproportionately distributed across the subnuclei (p<0.001), with SNc voxels being overrepresented among the statistically significant voxels (**Figure 2*C***).

**Figure 2.**
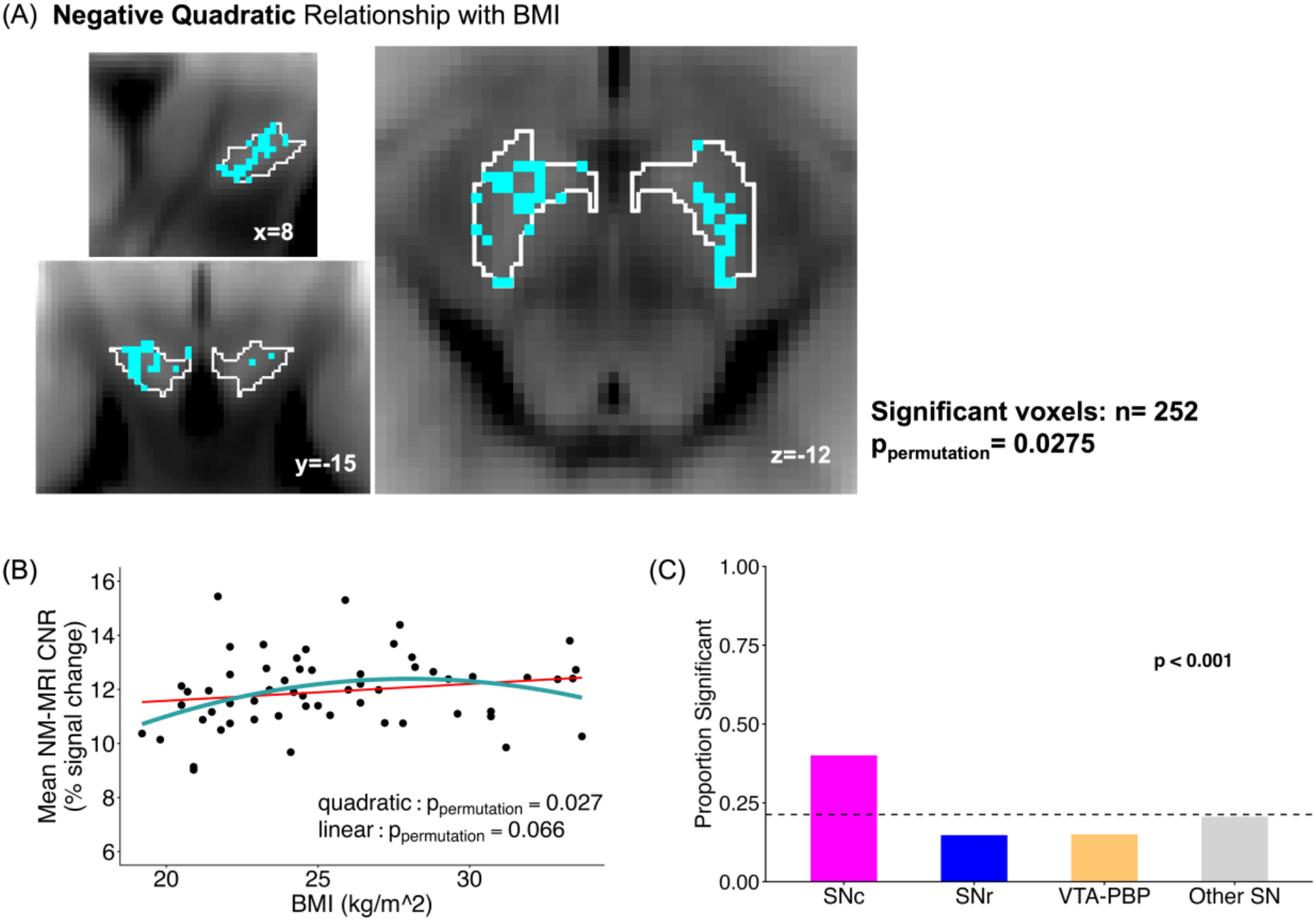
NM-MRI CNR correlates with BMI. **(A)** Map of SN-VTA voxels (light blue) where NM-MRI CNR has a negative quadratic relationship with BMI (voxelwise regression analysis; p_permutation_=0.0275). The SN-VTA mask used for the voxelwise regression analysis is outlined in white. Maps are overlaid on the average NM-MRI CNR image from the study sample. Axial view on the right, sagittal view on the top left, coronal view on the bottom left. **(B)** Scatter plot and quadratic fit (light blue line) showing the relationship between the mean NM-MRI CNR across the entire SN-VTA mask and BMI. The linear fit from the post-hoc model exploring only the linear relationship between BMI and NM-MRI is included with p_permutation_=0.066 from the voxelwise regression analysis (red line). **(C)** Distribution of significant voxels across the three SN-VTA subnuclei (SNc, SNr, VTA-PBP). Other SN represents remaining voxels in the SN-VTA mask that had low probability of inclusion in the other three subnuclei. Reference line is drawn at 0.213 (252/1183). Voxelwise regression analyses were controlled for age, sex, and race. *Key*: BMI: Body Mass Index; CNR: contrast-to-noise ratio; NM-MRI: neuromelanin magnetic resonance imaging; PBP: parabrachial pigmented nucleus; ROI: region of interest; SN: substantia nigra; SNc: Substantia nigra pars compacta; SNr: Substantia nigra pars reticulata; VTA: Ventral tegmental area

We then tested the linear relationship between BMI and NM-MRI CNR. As such, we used regression model A (as shown in section 2.4) without the quadratic BMI term. There was a positive linear relationship between BMI and NM-MRI CNR (184 positive voxels, p_perm_= 0.066; **Figure 2*B***). Model fit for the linear vs. the quadratic models was compared in MATLAB. When compared to the linear model, the quadratic model showed a slightly better fit (See **Supplementary Material**).

### 3.3 NM-MRI signal and single-echo EPI-derived eR2* signal: positive association

Voxelwise regression of the relationship between NM-MRI CNR and the eR2* signal (inverse of T2* signal) revealed a positive association in the SN-VTA (217 positive voxels, p_perm_=0.011; **Figure 3*A*, 3*B***), but not in the ICC control ROI (p_perm_=0.294; **Figure 3*D*, 3*E***). The statistically significant voxels for the eR2* SN-VTA model were disproportionately distributed across the subnuclei (p<0.001), with SNr voxels being overrepresented among the statistically significant voxels (**Figure 3*C***).

**Figure 3.**
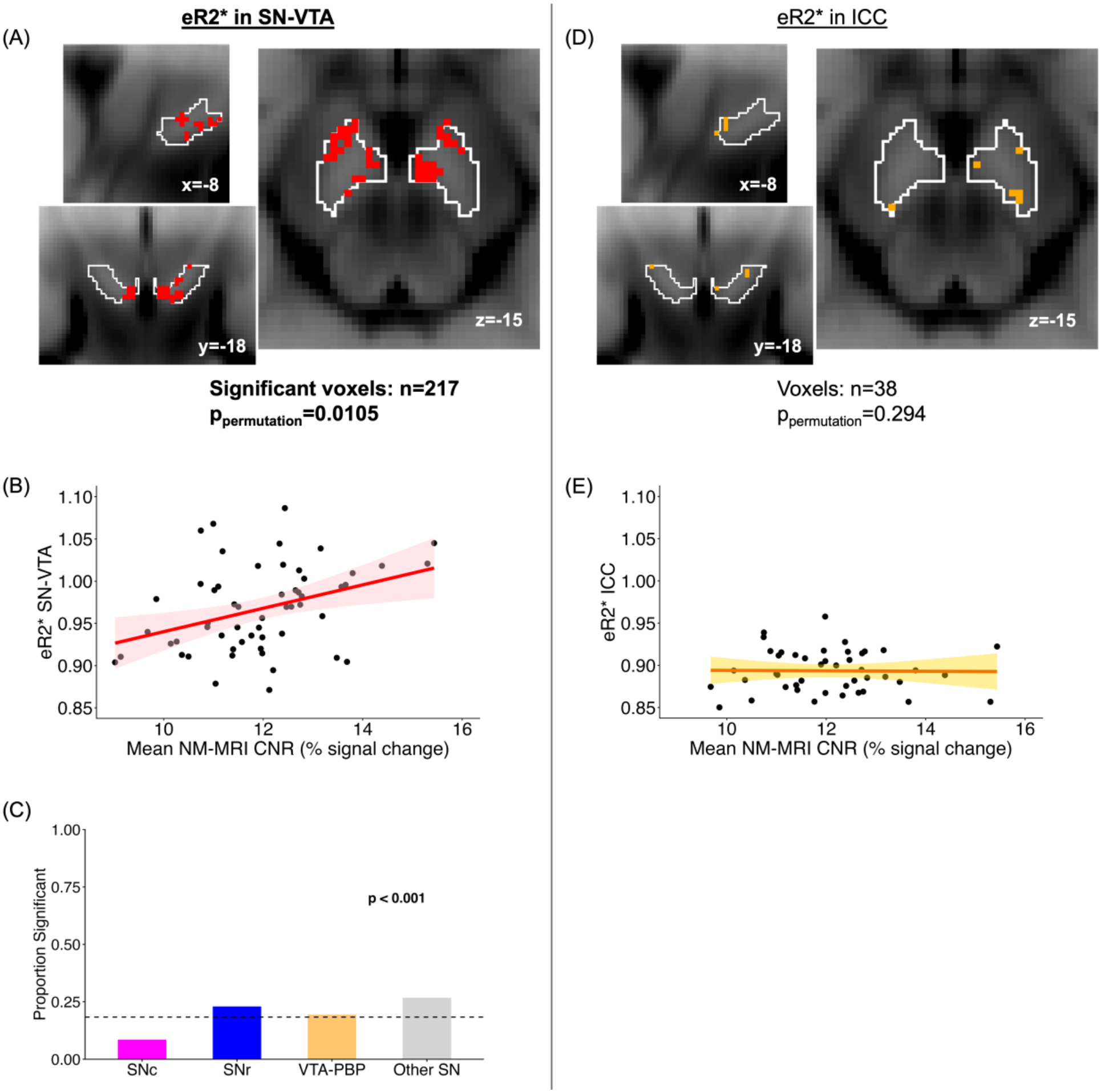
NM-MRI CNR correlates with eR2*. NM-MRI CNR correlates with mean eR2* signal in the SN-VTA (**A-C**), but not in the reference region (ICC; **D-E**). **(A)** Map of SN-VTA voxels (red) where NM-MRI CNR has a positive linear relationship with the mean eR2* signal in the SN-VTA (voxelwise regression analysis; p_permutation_=0.0105). Axial view on the right, sagittal view on the top left, coronal view on the bottom left. **(B)** Scatter plot and linear fit showing the relationship between the mean NM-MRI CNR across the entire SN-VTA mask and the mean eR2* signal in the SN-VTA. **(C)** Distribution of significant voxels across the three SN-VTA subnuclei (SNc, SNr, VTA-PBP). Other SN represents remaining voxels in the SN-VTA mask that had low probability of inclusion in the other three subnuclei. Reference line is drawn at 0.183 (217/1183). **(D)** Map of SN-VTA voxels (orange) where NM-MRI CNR has a positive linear relationship with the mean eR2* signal in the ICC (voxelwise regression analysis; p_permutation_=0.294). Axial view on the right, sagittal view on the top left, coronal view on the bottom left. **(E)** Scatter plot and linear fit showing the relationship between the mean NM-MRI CNR across the entire SN-VTA mask and the mean eR2* signal in the ICC (reference region). Maps are overlaid on the average NM-MRI CNR image from the study sample. The SN-VTA mask used for the voxelwise regression analysis is outlined in white. Voxelwise regression analyses were controlled for BMI, age, sex, and race. *Key*: CNR: contrast-to-noise ratio; ICC: intracalcarine cortex; NM-MRI: neuromelanin magnetic resonance imaging; PBP: parabrachial pigmented nucleus; ROI: region of interest; SN: substantia nigra; SNc: Substantia nigra pars compacta; SNr: Substantia nigra pars reticulata; VTA: Ventral tegmental area

### 3.4 Post-hoc analyses: NM-MRI signal, single-echo EPI-derived eR2* signal and BMI interact

BMI was positively related to the eR2* signal in the SN-VTA (r=0.435, p<0.001), but not in the ICC (r=0.164, p=0.227).

BMI moderated the relationship between NM-MRI CNR and eR2* in the SN-VTA (211 negative voxels, p_perm_=0.012; **Figure 4*A*, 4*B***). Results were weaker but in a similar direction for the BMI and NM-MRI CNR interaction on eR2* in the ICC control region (122 negative voxels, p_perm_=0.051; **Figure 4*D*, 4*E***). Specifically, participants in the healthy BMI group (BMI less than 25 kg/m^2^) showed a positive relationship between NM-MRI CNR and eR2* in the SN-VTA, whereas for those in the high BMI group (BMI greater than or equal to 25 kg/m^2^), NM-MRI CNR and eR2* in the SN-VTA were not related.

**Figure 4.**
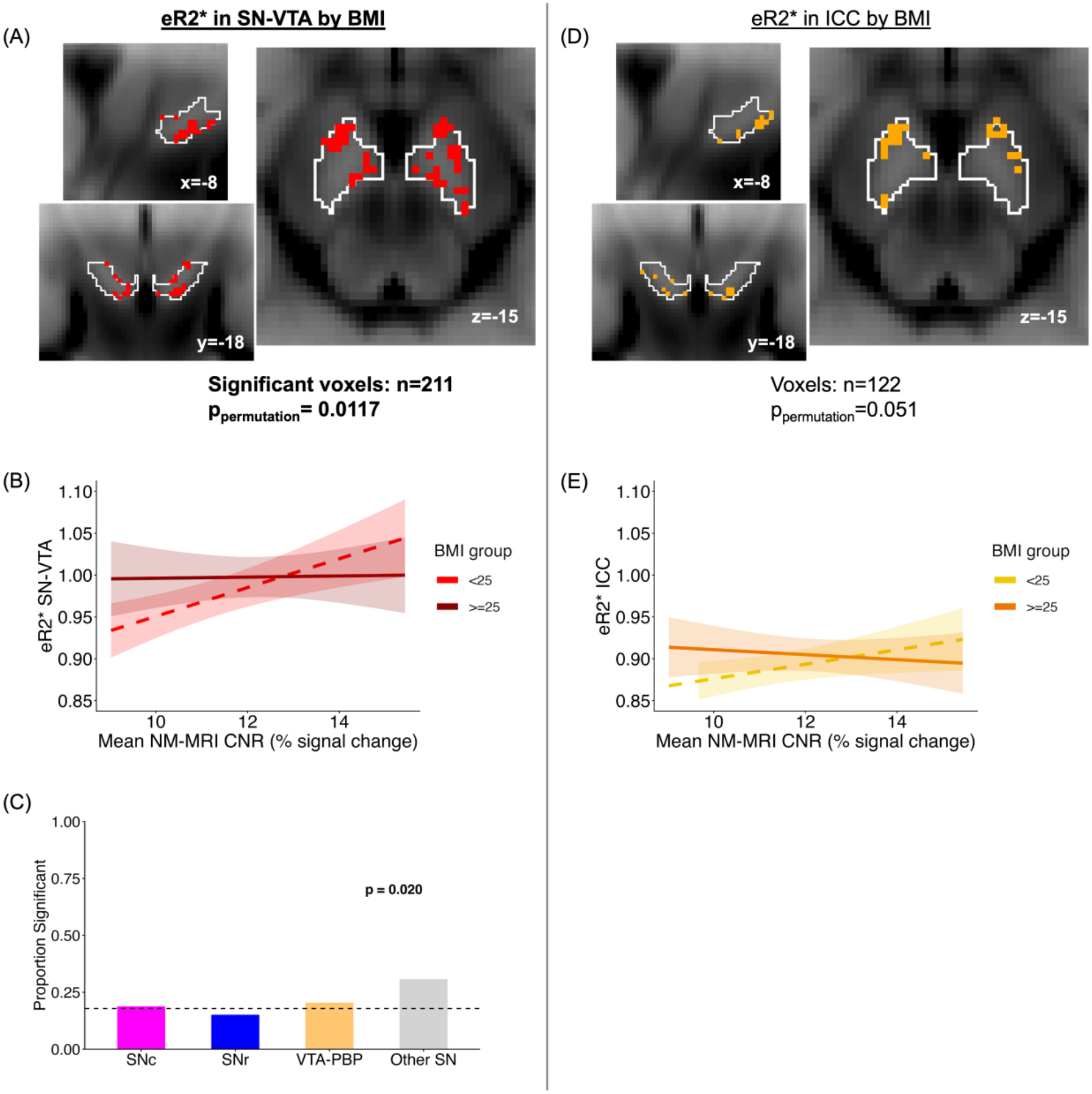
Effects of NM-MRI CNR and BMI on eR2*. Interaction of NM-MRI CNR and BMI on eR2*. **(A)** Map of SN-VTA voxels (red) where there is a BMI-by-NM-MRI CNR interaction effect on the mean eR2* signal in the SN-VTA (voxelwise regression analysis; p_permutation_=0.0117). Axial view on the right, sagittal view on the top left, coronal view on the bottom left. **(B)** Interaction plot showing the significant BMI-by-mean NM-MRI CNR interaction effect on mean eR2* in the SN-VTA. **(C)** Distribution of significant voxels across the three SN-VTA subnuclei (SNc, SNr, VTA-PBP). Other SN represents remaining voxels in the SN-VTA mask that had low probability of inclusion in the other three subnuclei. Reference line is drawn at 0.178 (211/1183). **(D)** Map of SN-VTA voxels (orange) where there is a BMI-by-NM-MRI CNR interaction effect on mean eR2* signal in the ICC (reference gray matter region). The interaction effect had p_permutation_=0.051 (voxelwise regression analysis). Axial view on the right, sagittal view on the top left, coronal view on the bottom left. **(E)** Interaction plot showing the weaker BMI-by-mean NM-MRI CNR interaction effect on mean eR2* in the ICC. Maps are overlaid on the average NM-MRI CNR image from the study sample. The SN-VTA mask used for the voxelwise regression analysis is outlined in white. Voxelwise regression analyses were controlled for age, sex, and race. *Key*: BMI: body mass index; CNR: contrast-to-noise ratio; ICC: intracalcarine cortex; NM-MRI: neuromelanin magnetic resonance imaging; PBP: parabrachial pigmented nucleus; ROI: region of interest; SN: substantia nigra; SNc: Substantia nigra pars compacta; SNr: Substantia nigra pars reticulata; VTA: Ventral tegmental area

The statistically significant voxels for the eR2* SN-VTA model were not disproportionately distributed across the subnuclei, but there were more significant voxels in part of the SN-VTA mask that were not assigned in any subnucleus (p=0.02) (**Figure 4*C***).

### 3.5 NM-MRI signal and cognitive outcomes

#### 3.5.1 Cognitive Flexibility

NM-MRI CNR had a negative relationship with the latency switch score (248 negative voxels, p_perm_=0.006; **Figure 5*A*, 5*B***), where higher NM-MRI CNR was associated with lower latency score and thus greater cognitive flexibility (i.e., greater ability to adapt to the switch trials). BMI was not associated with the latency switch cost score (p=0.936), so it was not included in this model.

**Figure 5.**
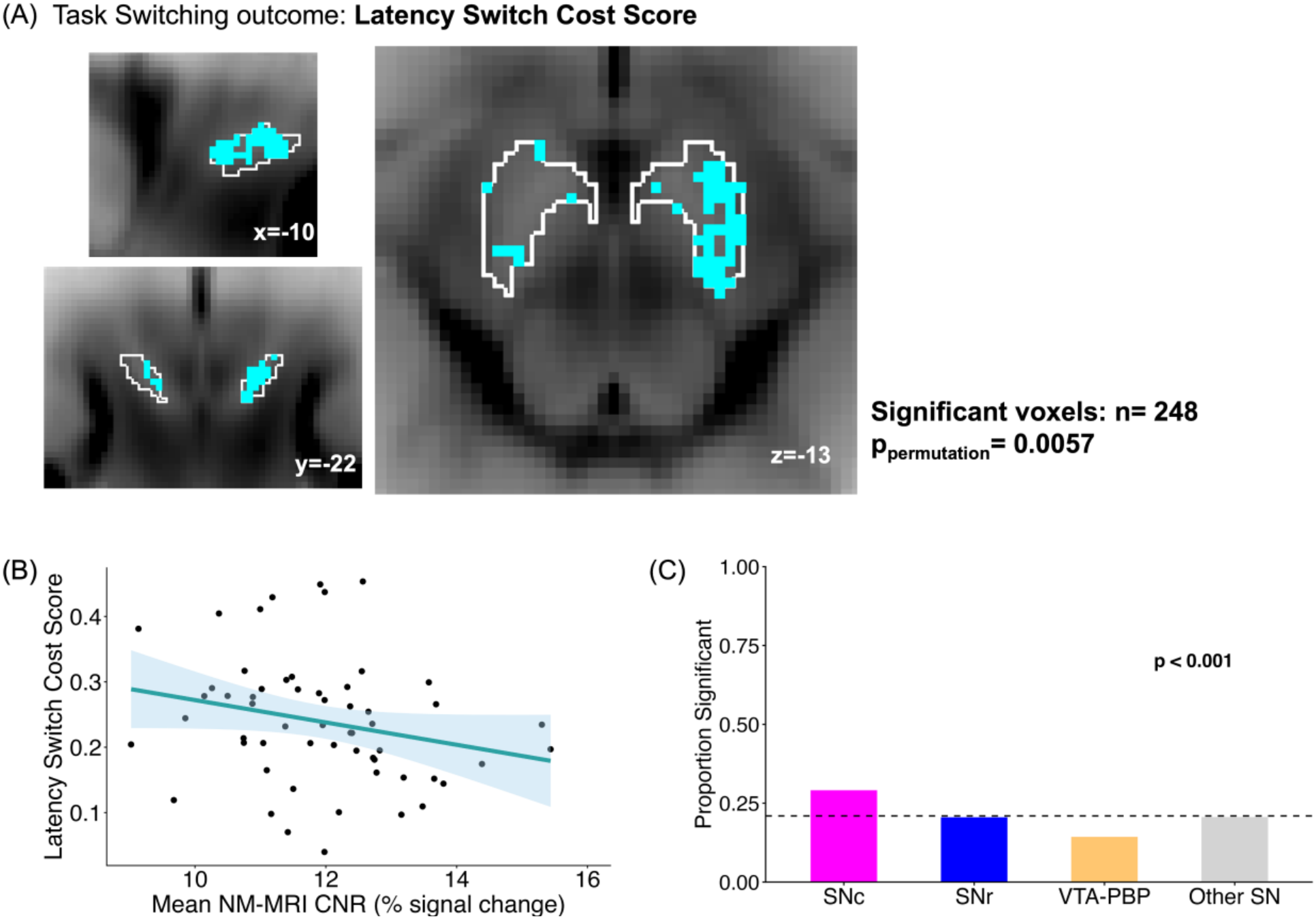
NM-MRI CNR correlates with cognitive flexibility. **(A)** Map of SN-VTA voxels (light blue) where NM-MRI CNR has a negative linear relationship with latency switch cost score (voxelwise regression analysis; p_permutation=_0.0057). The SN-VTA mask used for the voxelwise regression analysis is outlined in white. Maps are overlaid on the average NM-MRI CNR image from the study sample. Axial view on the right, sagittal view on the top left, coronal view on the bottom left. **(B)** Scatter plot and linear fit showing the relationship between the mean NM-MRI CNR across the entire SN-VTA mask and the latency switch cost score. **(C)** Distribution of significant voxels across the three SN-VTA subnuclei (SNc, SNr, VTA-PBP). Other SN represents remaining voxels in the SN-VTA mask that had low probability of inclusion in the other three subnuclei. Reference line is drawn at 0.210 (248/1183). Lower latency switch cost score represents greater cognitive flexibility. Voxelwise regression analyses were controlled for age, sex, race, and pre-task hunger. *Key*: CNR: contrast-to-noise ratio; NM-MRI: neuromelanin magnetic resonance imaging; PBP: parabrachial pigmented nucleus; ROI: region of interest; SN: substantia nigra; SNc: Substantia nigra pars compacta; SNr: Substantia nigra pars reticulata; VTA: Ventral tegmental area

The statistically significant voxels for this model were disproportionately distributed across the subnuclei (p<0.001), with SNc voxels being overrepresented among the statistically significant voxels (**Figure 5*C***).

#### 3.5.2 Response Inhibition

Voxelwise regression analysis testing revealed a weak interaction of BMI and NM-MRI CNR on commission error rate (144 positive voxels, p_perm_=0.048; **Figure 6*A*, 6*B*).** This BMI-NM-MRI CNR interaction was not observed for the SSRT (55 positive voxels, p_perm_=0.205; **Figure 6*D*, 6*E***). Statistically significant voxels for the commission error rate model were not disproportionately distributed across the subnuclei (p=0.242) (**Figure 6*C***).

**Figure 6.**
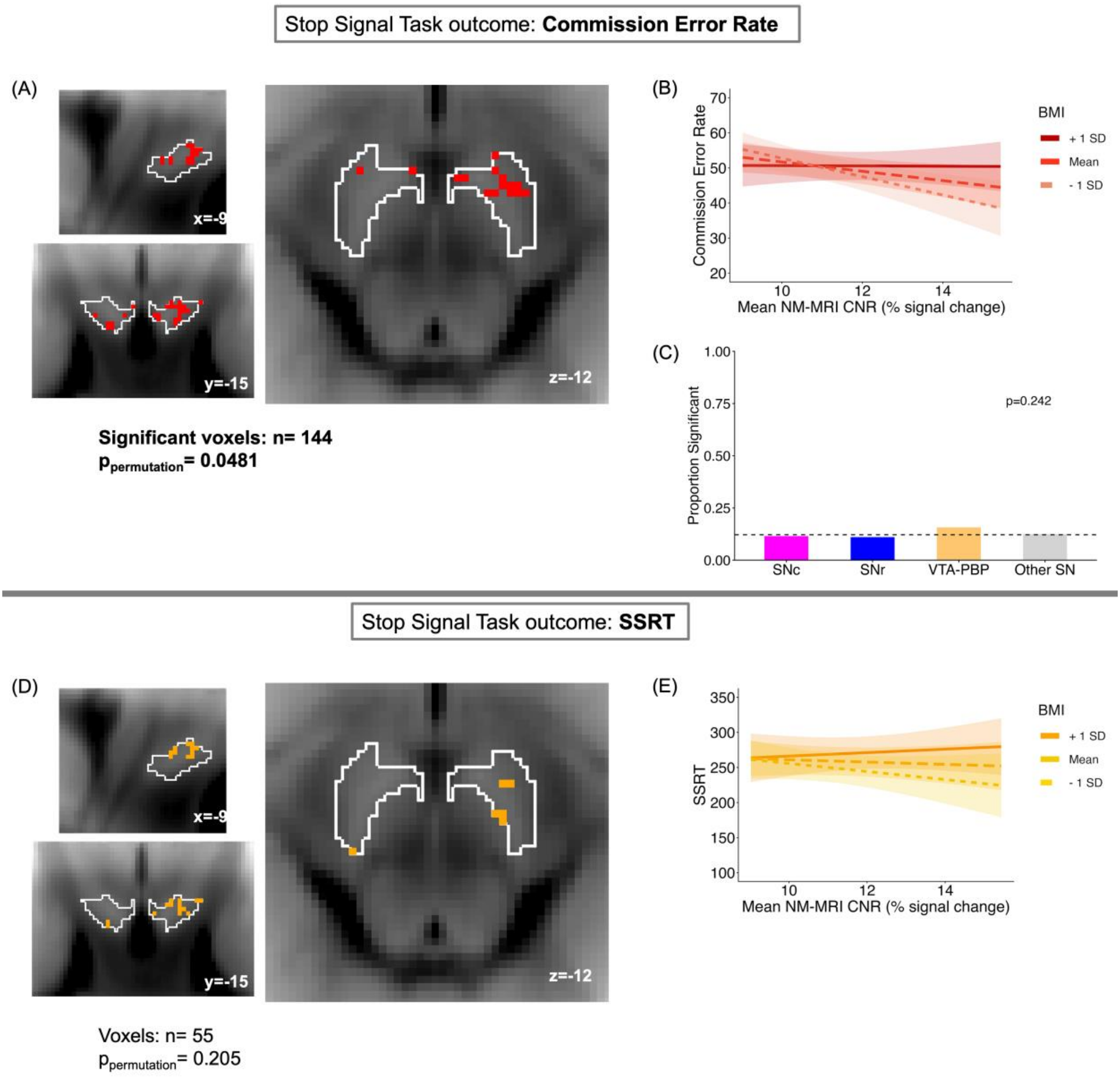
Effects of NM-MRI CNR and BMI on response inhibition. Weak interaction of NM-MRI CNR and BMI on response inhibition. **(A)** Map of SN-VTA voxels (red) where there is a BMI-by-NM-MRI CNR interaction effect on commission error rate from the stop signal task. The interaction effect had a p_permutation_=0.0481 (voxelwise regression analysis). Axial view on the right, sagittal view on the top left, coronal view on the bottom left. **(B)** Interaction plot showing the BMI-by-mean NM-MRI CNR interaction effect on commission error rate. **(C)** Distribution of significant voxels across the three SN-VTA subnuclei (SNc, SNr, VTA-PBP). Other SN represents remaining voxels in the SN-VTA mask that had low probability of inclusion in the other three subnuclei. Reference line is drawn at 0.122 (144/1183). **(D)** Map of SN-VTA voxels (orange) where there is a BMI-by-NM-MRI CNR interaction effect on SSRT from the stop signal task. The interaction effect did not survive permutation testing (voxelwise regression analysis; p_permutation_=0.205). Axial view on the right, sagittal view on the top left, coronal view on the bottom left. **(E)** Interaction plot showing the BMI-by-mean NM-MRI CNR interaction effect on SSRT. Maps are overlaid on the average NM-MRI CNR image from the study sample. The SN-VTA mask used for the voxelwise regression analysis is outlined in white. Voxelwise regression analyses were controlled for age, sex, and race. *Key*: BMI: Body Mass Index; CNR: contrast-to-noise ratio; NM-MRI: neuromelanin magnetic resonance imaging; PBP: parabrachial pigmented nucleus; ROI: region of interest; SN: substantia nigra; SNc: Substantia nigra pars compacta; SNr: Substantia nigra pars reticulata; SSRT: stop signal reaction time; VTA: Ventral tegmental area

## 4 Discussion

The relationship between obesity and dopaminergic function has been widely studied (1), yet results remain discrepant (5,58). Emerging PET evidence in humans suggests that obesity is positively associated with increased striatal dopamine tone (12), but not dopamine receptor availability (11,12,59). Such PET studies are limited to postsynaptic signaling, examining either dopamine receptor availability or striatal dopamine release. Here, we utilized neuromelanin-sensitive MRI, a non-invasive method to examine pre-synaptic dopamine metabolism in the primary dopamine source – the midbrain. We observed that, at lower BMI, midbrain dopamine metabolism was closely associated with both midbrain iron and inhibitory control, and that these associations were attenuated at higher BMI.

Using NM-MRI, we observed that dopamine metabolism in the midbrain, indexed by the NM-MRI CNR, has a quadratic relationship with BMI, with an inverted-U shape: NM signal was positively related to BMI at low-to-moderate levels but at higher BMI levels, the relationship between the two was negative. This quadratic fit outperformed a linear fit, though results should be interpreted cautiously given the modest sample size and increased risk of overfitting higher-order effects. Reviewing evidence from PET studies, Horstmann et al., (2015) suggested a U-shaped quadratic relationship between post-synaptic dopaminergic signaling and adiposity, pointing to lower dopamine tone in overweight to moderate obesity and higher tone in severe obesity. At first glance, this relationship might seem in the opposite direction from our results. However, combining results examining NM content from cocaine use disorder in humans (Cassidy et al., 2020), postmortem human brain tissues (60) and rodent models of NM production in Parkinson’s disease (61), it appears that the relationship between NM content and dopamine release is not always positively related. NM is formed by oxidation of excess cytosolic dopamine that is not taken up into synaptic vesicles by the vesicular monoamine transporter-2 (VMAT2) (18). In substance use disorders as well as neurodegenerative disorders, the balance between cytosolic and synaptic dopamine is dysregulated. For instance, chronic cocaine use reduces VMAT2 expression (62), which leads to less dopamine in synaptic vesicles (and subsequent release to downstream targets) but more dopamine in the cytosolic pool – a mechanism that may explain the increased NM-MRI signal observed in cocaine users (Cassidy et al., 2020). It is possible this imbalance of cytosolic and synaptic dopamine is present in individuals with higher BMI and could explain the opposite direction of our presynaptic midbrain findings compared to the postsynaptic striatal PET findings (5,12). Notably, this opposite relationship between pre- and post-synaptic dopamine function was observed in a PET study measuring both endogenous dopamine synthesis capacity and striatal dopamine D2 receptor binding in the same individuals (13). However, replication in larger and independent samples will be critical to establish the robustness and directionality of these effects.

We observed a positive association between midbrain dopamine metabolism and iron deposition in the SN-VTA. This association attenuated when tested in a reference gray matter region (ICC), suggesting that iron deposition is not necessarily homogeneous across the brain and our findings are specific to dopaminergic regions. Importantly, BMI moderated the relationship between dopamine and iron in the SN-VTA: in individuals with lower BMI (<25), dopamine metabolism was positively correlated with iron deposition, whereas this coupling was disrupted at higher BMI (≥25). One plausible, speculative mechanism could involve differences in peripheral and central neuroinflammation between individuals with and without obesity (63,64), given that dopamine neurons are particularly sensitive to inflammatory cytokines (64). In individuals with lower BMI and thus lower systemic inflammation, dopaminergic function remains in a homeostatic equilibrium, with brain NM-MRI signal and eR2* values being closely related. In contrast, among individuals with higher BMI, this relationship appears to break down. Specifically, higher BMI was associated with poorer response inhibition performance, modestly reduced neuromelanin as evidenced from the inverted-U shaped quadratic relationship, and markedly elevated iron deposition independent of neuromelanin. The dissociation among these markers may indicate that obesity disrupts homeostatic NM-iron coupling, potentially driven by increased neuroinflammation.

We also observed that the relationship between midbrain dopamine and response inhibition accuracy was BMI-dependent. The midbrain plays a central role in reward learning, effort valuation, and cognitive control (65,66), and dopaminergic pathways are central in response inhibition modulation (67,68) with human studies detecting both striatal and extrastriatal dopamine release during successful stopping of a motor response and greater dopamine receptor availability in individuals with better response inhibition (68,69). Although the effects were marginal, we saw that, in individuals with lower/moderate BMI, better response inhibition was related to greater midbrain dopamine metabolism, underscoring dopamine’s role in motor control under normal physiologic conditions (70). However, in individuals with higher BMI, response inhibition was worse independent of the NM-MRI signal. While directionality is difficult to infer, obesity could blunt the influence of midbrain dopamine on successfully regulating inhibitory actions. This interaction between NM-MRI signal and BMI on the stop-signal task was significant only for commission error rate and not stop signal reaction time (SSRT). Although the direction of results was in the same direction for both, this slight difference could be attributed to the nature of the two measures used. Commission error rate reflects a binary index of inhibition failure (failed vs. successful Stop trials), while SSRT provides a measure of stopping latency (i.e., time required to inhibit an already initiated motor response), with participants being able to adjust their stopping speed without necessarily changing their commission error rate. As such, commission error rate captures the extremes of response inhibition which could explain the more robust results with the NM-MRI signal and BMI.

Greater midbrain dopamine was also associated with better cognitive flexibility but this relationship was present independent of BMI. Cognitive flexibility is a core executive function that supports adaptive decision-making and is dependent on dopaminergic signaling, with PET studies and pharmacological manipulations showing that dopamine availability facilitates behavioral adaptations (71). The finding that better flexibility relates to greater midbrain dopamine metabolism aligns with prior work linking dopamine tone to improved performance on cognitive switching tasks (72,73). This relationship mirrors the positive association observed between response inhibition and dopamine function in our stop-signal task, suggesting that within a relatively intact dopaminergic system without extreme dysregulation, greater dopamine synthesis may support multiple facets of executive function (74). The absence of a significant BMI-cognitive flexibility relationship, despite shared associations with dopamine metabolism, may reflect a threshold or temporal effect: prolonged exposure to elevated body weight may be required before underlying neurobiological changes translate into measurable behavioral deficits.

Several limitations warrant consideration. The cross-sectional design precludes causal inference regarding whether altered NM signal is a consequence or antecedent of obesity, with longitudinal designs needed to clarify the causal direction. Additionally, NM-MRI is not a direct measure of evoked or tonic dopamine release and cannot provide any information about transient dopamine fluctuations. Instead, it provides a composite reflection of long-term cumulative dopamine metabolism. Thus, assuming the integrity of dopaminergic neurons in cognitively healthy adults, it cannot differentiate between changing rates of dopamine metabolism, i.e., between an individual who experienced greater dopamine metabolic events earlier in life that slowed down over time vs. an individual with a relatively steady midbrain dopaminergic function. While these results provide a novel multimodal perspective of midbrain dopamine in obesity, they should not be overinterpreted as definitive evidence of nonlinear dopaminergic alterations without confirmatory studies. Results highlights the need for multi-modal imaging studies in obesity that combine the benefits of PET imaging, neuromelanin-sensitive, iron-sensitive and functional MRI.

In sum, NM-MRI provided novel insights into the complex relationship between midbrain dopamine, obesity and cognitive function. Midbrain dopamine metabolism shows an inverted U-shaped quadratic relationship with BMI. At lower BMI, midbrain dopamine metabolism, iron handling, and inhibitory control tracked together; at higher adiposity these associations weakened or were no longer detectable, pointing to a breakdown in the coordination among these systems rather than a uniform shift in any single measure. Moreover, obesity interacts with midbrain dopamine to attenuate response inhibition. This hints at a dopamine-mediated mechanism behind the previously established relationship between obesity and impulsivity. Further, we observed that this proxy measure of midbrain dopamine positively correlated with a proxy measure of midbrain iron deposition, with BMI moderating the relationship. Together, these findings support the hypothesis that obesity is linked to dysregulated dopamine metabolism and highlight the need for multimodal imaging approaches focusing both on pre- and post-synaptic neurotransmission to fully capture the intricacies of dopamine signaling.

## Disclosures

Dr. Wengler reports having filed patents for the analysis and use of neuromelanin-sensitive magnetic resonance imaging in central nervous system disorders licensed to Terran Biosciences with no royalties received. The remaining authors have no conflicts of interest to disclose.

## Acknowledgements

This work was supported by the National Institute of Diabetes and Digestive and Kidney Diseases [R01DK112317 (PI: KSB)]. The authors would like to thank the study participants. We would also like to thank Drs. Jason Langley and Xiaoping P. Hu for providing us with the NM-MRI sequence; the Biomedical Research Imaging Center (BRIC) at UNC-CH for their assistance in MRI data collection and the Renaissance Computing Institute (RENCI) at UNC-CH for brain imaging data storage and server access.

## Data Availability

Data are available upon request from the corresponding author.

## CRediT authorship contribution statement

**Afroditi Papantoni**: Conceptualization, Methodology, Project administration, Software, Formal Analysis, Investigation, Writing - Original Draft, Visualization. **Kenneth Wengler**: Methodology, Software, Writing - Review & Editing. **Valerie L Darcey**: Writing - Review & Editing. **Jessica H Liu**: Writing - Review & Editing. **Elayna R Seago**: Writing - Review & Editing. **Alexandra G DiFeliceantonio**: Conceptualization; Software, Writing - Review & Editing. **Kyle S Burger**: Conceptualization, Methodology, Resources, Writing - Review & Editing, Supervision, Funding acquisition.

## Notes

### Author Declarations

IRB of the University of North Carolina at Chapel Hill gave ethical approval for this work (IRB Number: 21-0871).

