## Supplementary Materials for "Neuromelanin-sensitive MRI reveals BMI-related differences in midbrain dopamine metabolism, iron and inhibitory control"

1. **Supplementary Methods**
   1.1 **Detailed Description and Quality Control of Cognitive Measures**

*Cognitive flexibility:* A task switching paradigm was used to measure cognitive flexibility. Task-switching paradigms have long been used as a reliable measure of executive function and cognitive flexibility (1,2). The task was run in PsychoPy (v2022.1.1). In each trial, participants were shown a number-letter pair on the screen, composed of numbers 1-6 and letters A, E, U, P, S, W. Each time, participants were asked to respond only to the number or only to the letter on the screen. On number trials, participants were instructed to use their dominant hand and press ‘N’ if the number on the screen was odd or ‘M’ if the number was even. On letter trials, they were instructed to press ‘N’ for vowels and ‘C’ for consonants. Trials directly following a change in the task to be performed (switching from letter to number or number to letter) are called switch trials and are considered more difficult and less accurate than nonswitch trials. The overall sequence of trials alternated as [6 nonswitch trials – 6 switch trials – 6 nonswitch trials – 6 switch trials], while switch trials alternated in pairs (letter–letter–number–number–letter–letter). Overall, participants completed 1 practice block and 5 regular blocks with 24 trials per block. Trial duration was 2500ms. Prior to scoring the task, reaction time (RT) data were cleaned to remove outliers following previous guidelines (3) as follows: (a) standard deviation (SD) and mean RTs were calculated for each participant within each of the four trial types (switch vs. nonswitch by number vs. letter), (b) RTs less than 200ms were replaced with participant’s mean RT within trial type, (c) RTs greater than 3 SDs above the participant’s within-trial type mean were replaced with that participant’s cutoff (i.e., exactly the meanRT+3SD).

The main outcome variable assessed was latency score, calculated as [average RT for switch trials] minus [average RT for nonswitch trials]. Higher scores indicate greater costs to switching as it takes someone longer to respond to the switch vs. nonswitch trials, with lower scores representing greater cognitive flexibility.

*Response inhibition*: The stop signal task (SST) was used to measure response inhibition (4). The SST was adapted from Pickering et al. 2020 (5) and run in PsychoPy (v2022.1.1). Participants completed two practice blocks with 8 trials each, and four regular blocks with 64 trials each. During each trial, a fixation cross was presented in the center of the screen for 500 ms, followed by a black screen (250-500 ms). Following that, the Go stimulus – a green arrow – appeared in the center of the screen for 70ms. Participants were instructed to press the letter ‘O’ or ‘P’ on the keyboard, depending on the direction of the arrow (leftward or rightward, respectively) as quickly as they could. For the Stop trials, a red square appeared for 70ms after a variable stop-signal delay (SSD) following the Go stimulus, and participants were instructed to withhold their response. The starting point for the SSD was at 205ms for all participants and was adjusted based on performance in a one-up/one-down tracking procedure by 50ms (i.e., after a successful Stop, the SSD increased by 50ms, and after a failed Stop, the SSD decreased by 50ms). Within each regular block, there were 48 (75%) Go trials and 16 (25%) Stop trials.

The main outcome variable of the task, stop-signal reaction time (SSRT), provides an individualized measure of inhibitory control by estimating the time it takes to stop an already initiated response. Lower SSRT indicates better response inhibition (6,7). The SSRT was estimated using the quantile method (6,8). The mean SSD was subtracted from the Nth percentile of the correct Go RT distribution, where N corresponds to the proportion of failed stop trials. Hence, the SSRT reflects the average time that an individual requires to successfully inhibit a motor response approximately 50% of the time (6,8–10), with longer SSRTs representing poorer response inhibition. We included all four regular blocks in the calculation of the SSRT, and applied the following criteria to exclude outliers sequentially: (a) percent inhibition on Stop trials less than 25% or greater than 75% *(excluded n=1)*, (b) percent Go response less than 60% *(excluded n=2)*, (c) percent Go errors (i.e., wrong arrow) greater than 10% *(excluded n=3)*, and (d) SSRT estimate that is negative or less than 65 ms *(excluded n=1)* (9). These criteria as described in (9) are used to ensure that participants understood and followed task instructions, paid attention throughout the task, and did not slow down their “Go” responses in anticipation of the “Stop” signal. In total, seven participants were outliers due to poor task performance and were removed from all outcome variable calculations. In addition to the SSRT, we used the commission error rate as a second outcome variable. Commission error rate represents the percent of Stop trials where participants failed to inhibit their response (i.e., impulsively pressed the button).

1.2 **MRI Acquisition Parameters**

*Structural MRI data acquisition parameters:* Anatomical images were obtained using a T1-weighted magnetization-prepared rapid-acquisition gradient echo (MPRAGE) sequence with TR = 2400 ms, TE = 2.24 ms, flip angle = 8°, matrix = 320×300, FOV = 256×240×167 mm^3^, slice thickness = 0.8 mm, and voxel size 0.8×0.8×0.8 mm^3^.

*NM-MRI data acquisition parameters:* NM-MRI images were obtained using a two-dimensional gradient recalled echo pulse sequence with magnetization transfer contrast with TR=260 ms, TE=3.07 ms in one scanner and TE=3.14 ms in the other scanner, flip angle=40°, matrix = 416×512, FOV = 162×200×30, 10 slices with interleaved acquisition, slice gap =0 mm, slice thickness = 3 mm, voxel size 0.39×0.39×3 mm^3^, 440 Hz/pixel bandwidth, magnetization transfer frequency offset=1500 Hz for 5 consecutive acquisitions, based on previously published custom sequences (11). The slice-prescription protocol consisted of orienting the image stack along the anterior commissure–posterior commissure (AC-PC) line and placing the top slice at the bottom of the thalamus as determined by the midsagittal section. This protocol provided coverage of substantia nigra (SN)-containing portions of the midbrain.

*Functional MRI data acquisition parameters:* Functional images were obtained using a T2*-weighted echo planar imaging (EPI) pulse sequence with TR = 2010 ms, TE = 23 ms, flip angle = 80°, matrix = 72×72, FOV = 216×216×108 mm^3^, 36 slices with interleaved acquisition, slice gap = 0 mm, slice thickness = 3 mm, and voxel size 3×3×3 mm^3^. Images were acquired along the AC-PC transverse, oblique plane as determined by the midsagittal section. For the fMRI data, subjects completed two runs of a naturalistic resting state paradigm (each run was 8min48s long with 260 volumes acquired), where they passively watched food cooking videos with audio. One run included a video of a man making brownies (“sweet” run) and the other included a video of the same man making a chicken casserole (“savory” run). Order of videos across participants was randomized. The clips were downloaded from YouTube, both by the same creator (12,13). Both savory and sweet videos had the same background/setting, and same duration (8:34min for savory; 8:33min for sweet). Runs were concatenated for the analysis.

2. **Supplementary Results**
   2.1 **Voxelwise regression analysis results after adjusting for medication usage**
       2.1.1 **NM-MRI signal and BMI: inverted-U association**

Exploring the relationship between BMI and NM-MRI CNR after adjusting for antidepressant medication usage remained significant with a negative quadratic relationship (253 negative voxels, p_perm_=0.028).

For the post-hoc analysis with the linear model, there was still a slightly positive linear relationship (192 positive voxels, p_perm_=0.058).

2.1.2 **NM-MRI signal and single-echo EPI-derived eR2* signal: positive association**

Voxelwise regression analysis on the effects of NM-MRI CNR on the eR2* signal revealed that eR2* in the SN-VTA was positively related to NM-MRI CNR even after adjusting for antidepressant medication (216 positive voxels, p_perm_=0.010).

2.1.3 **Post-hoc analyses: NM-MRI signal, single-echo EPI-derived eR2* signal and BMI interact**

Voxelwise regression analysis on the effects of BMI and NM-MRI CNR on eR2* in the SN-VTA revealed an interaction effect that remained significant when controlling for antidepressant medication usage (206 negative voxels, p_perm_=0.012).

2.1.4 **NM-MRI signal and cognitive outcomes**

*Cognitive Flexibility:* Voxelwise regression analysis on the effects of NM-MRI CNR on the latency switch cost score revealed a negative correlation where higher NM-MRI CNR was associated with lower latency score and thus greater cognitive flexibility (i.e., greater ability to adapt to the switch trials) even after adjusting for antidepressant medication usage (247 negative voxels, p_perm_=0.007).

*Response Inhibition:* The relationship between BMI and NM-MRI CNR on response inhibition was slightly attenuated after controlling for antidepressant medication usage (126 positive voxels, p_perm_=0.063).

2.2 **Comparing model fit of the quadratic and linear BMI models**

A comparison of model fit metrics between the quadratic and linear BMI models is provided below. The models were compared in MATLAB. We compared a linear model (CNR ~ BMI + covariates) against a quadratic model adding a BMI² term. In the linear model, BMI was not associated with CNR at any voxel surviving correction (peak β = 0.03, p = 0.79; cluster-level p_permutation_ = 0.066). Allowing a quadratic term revealed a region of voxels in which CNR showed an inverted-U relationship with BMI (negative BMI² coefficient) that survived permutation-based familywise correction (p_permutation_ = 0.027; peak voxel β = -0.098, t(52) = -4.28, nested F(1,52) = 18.2). The fitted curve peaked at BMI ≈ 27 and declined thereafter, with a consistent turning point across the cluster (median 26.7, range 26.4-27.2). The absence of a linear effect alongside a significant quadratic term indicates the BMI-CNR relationship is non-monotonic: a strictly linear model fails to detect it because the ascending and descending limbs cancel. This non-linearity was anatomically specific, as the linear model was preferred across the remainder of the mask.

**Supplementary Figure 1.** Masks used across all analyses

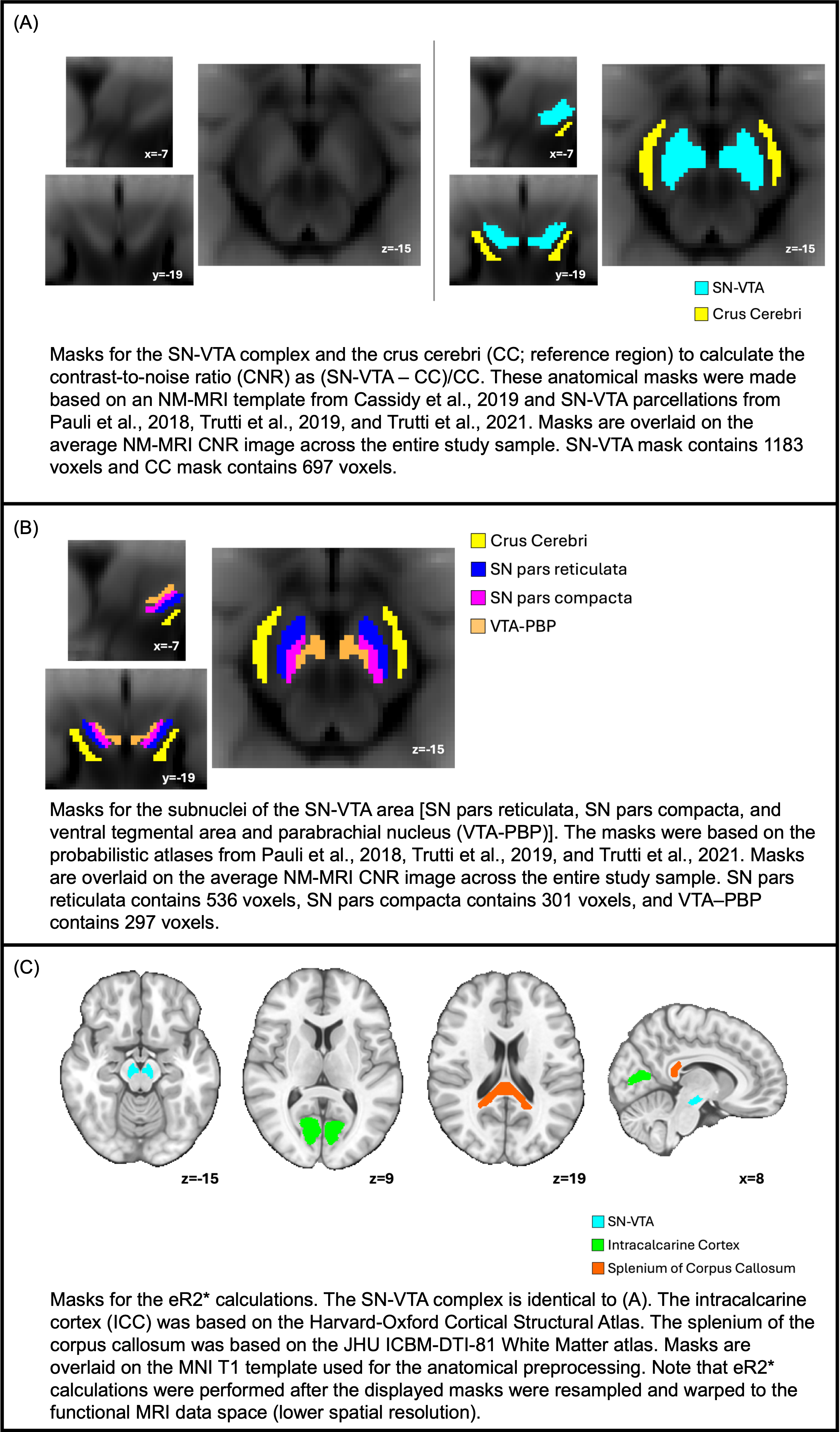
